# The health crisis beyond Ebola: mortality and health survey in conflict-affected Mweso and Walikale, eastern Democratic Republic of the Congo

**DOI:** 10.64898/2026.12.19.26370973

**Authors:** Mitima Jean-Marie Limenyande, Eve Robinson, Marcelo Fernandez, Yulia Filina, Abdou Musengetsi, Placide Busara, Bertin Wenga, Luhembwe Salumu, Michael Adeyemi Lawal, Aula Abbara, Lindsay Bryson, Antonio Isidro Carrion Martin

**Affiliations:** Médecins sans Frontières, Goma, Democratic Republic of the Congo; Ministry of Health, Democratic Republic of the Congo; Médecins sans Frontières, Amsterdam, The Netherlands; Médecins sans Frontières, London, United Kingdom

**Keywords:** Eastern Democratic Republic of the Congo, North Kivu, Mweso, Walikale, crude mortality rate, under-5 mortality, conflict, health-seeking behavior, Ebola virus disease, malaria, mortality survey

## Abstract

**Introduction:** The current 2026 17^th^ Ebola Virus Disease (EVD) outbreak in the eastern Democratic Republic of the Congo (DRC), has arisen in a region plagued by protracted conflict, recurrent displacement, and fragile health systems. Mweso and Walikale, two health zones (HZs) in North Kivuremain at high risk of community transmission. Médecins Sans Frontières (MSF) completed a mortality and health survey, before the declaration of the EVD outbreak, to inform health programming and advocacy. The findings from this study can also inform EVD preparedness and response.

**Methods:** We carried out two two-stage cluster sampling surveys in Mweso and Walikale HZs, in North -Kivu, DRC. In each HZ, we selected 40 clusters from a list of villages/neighborhoods using probability of selection proportional to population size. Within each cluster, we used GIS data to randomly select starting points to select 19 households. Data were collected in February and April 2026 in Mweso and Walikale respectively. The recall periods spanned from 360 to 368 days, and 385 to 397 days for Mweso and Walikale respectively. Information collected included demographic characteristics (age and sex), dates of arrival and departure, date and cause of deaths, pregnancy status and outcomes, morbidity and health seeking behavior among household members. Mortality rates were calculated as the number of deaths/10,000 persons/day using the individual person-day contribution of all household members.

**Results:** The crude mortality rate (CMR) in Mweso was 0.91 (CI: 0.74–1.09) deaths/10,000 persons/day, while the under 5 mortality rate (U5MR) was 1.60 (CI: 1.07–2.14) deaths/10,000 persons/day. In Walikale, the CMR was 0.40 (CI: 0.30– 0.51) deaths/10,000 persons/day, and the U5MR was 0.77 (CI: 0.36–1.17) deaths/10,000 persons/day. The most frequently reported cause of death in both HZs was fever/ malaria, accounting for 27.4% (CI: 18.7–36.2%) of deaths in Mweso and 20.2% (CI: 9.6–30.9%) of deaths in Walikale. Violence was the second most frequently reported cause of death in Mweso, responsible for 22.1% (CI: 10.5–33.8%) of deaths.

The most reported illnesses were fever/malaria (62.0% and 57.9% of ill people in Mweso and Walikale respectively) followed by diarrhoea (11.2% and 10.3%). Care was sought by the last ill person in the household at a medical facility in 69.9% (CI: 66.3–73.4) of Mweso households, and 57.6% (CI: 54–61.3%) of Walikale households. When care was not sought at a healthcare facility, attending a pharmacy or a traditional practitioner were reported respectively by 85% (CI: 79.4–90.6%) and 9.4% (CI: 4.8–13.9%) of Mweso households, and 82% (CI: 77–87%) and 12.3% (CI: 8–16.6%) of Walikale households.

**Conclusion:** These findings provide robust population health indicators to inform health programming, including EVD outbreak preparedness and response.

The high crude and under-five mortality rates, and the high percentage of violence and fever/malaria related deaths reflect the combined impact of active conflict, displacement, disrupted livelihoods, poor living conditions, and reduced access to timely healthcare. In this context, EVD response activities should not occur in isolation of a wider humanitarian response urgently needed by these populations.

## Introduction

The current Ebola Virus Disease (EVD) outbreak in the eastern Democratic Republic of the Congo (DRC), caused by Bundibugyo ebolavirus, was declared on the 15^th^ of May 2026, it is the 17^th^ EVD outbreak registered in DRC and it is happening in a region that has been affected, for decades, by protracted conflict, recurrent displacement, and fragile health systems [1–3]. As of 29^th^ November 2026, 12,366 confirmed cases and 6,082 deaths had been reported from six different provinces, including 3,371 confirmed cases and 1,891 deaths from North Kivu province. In such settings, preparedness and response efforts cannot rely solely on EVD outbreak-specific indicators such as suspected cases identification, alerts investigation, and laboratory confirmations [4]. They must also be informed by a broader understanding of the pre-existing health status of the affected populations [2]. Baseline mortality and health indicators are therefore essential to interpret the impact of the outbreak, identify excess mortality, and guide outbreak and other health priorities for such humanitarian contexts [5].

Mweso and Walikale, two health zones (HZs) in North Kivu have already reported suspected EVD cases and remain vulnerable to transmission [3]. Médecins Sans Frontières (MSF) Operational Centre Amsterdam has been working in the provinces of North Kivu since the early 1990s, and in Mweso and Walikale since 2008 and 2003 respectively. MSF supports multiple health structures in these HZs including both general referral hospitals and 15 health centres.

This paper presents key findings from a mortality and health survey conducted by MSF in the two HZs before the 17^th^ EVD outbreak in DRC was declared. The primary aim of this survey was to generate robust population-level evidence on mortality, morbidity, access to care, health-seeking behavior, malnutrition and vaccination coverage. These indicators are essential for understanding the overall health situation of the population and to inform health programming. Beyond the strategic value for health programming in Mweso and Walikale, in the context of the current unprecedented EVD outbreak the indicators provided by this survey can also inform EVD outbreak response activities.

## Methods

### Survey design, area and population

We conducted two two-stage cluster sampling surveys in Mweso and Walikale HZs, North -Kivu, DRC.

The survey population included all people living, or who had lived, in the survey area during the recall period. Information on current population estimates were based on available figures obtained in the DHIS2 for the Ministry of Health (MoH); triangulated with data from the Health Zone Central Office (*Bureau Central de la Zone de Sante*; BCZ). The estimated total population was 256,083 in Walikale and 564,809 in Mweso.

A household was defined as a group of people who were under the responsibility of one person or head of household, regularly sleeping under the same roof and eating together.

A member of the household was defined as a person who was part of the household during the recall period. This included people who had died or moved out but were a member of the household at any time during the recall period.

### Recall period

In Mweso the recall period spanned from 1 March 2025 to the day of the interview (23 February to 3 March 2026, recall period of 360 to 368 days). For Walikale the recall period spanned from 1 April 2025 to the day of the interview (20 April to 2 May 2026, recall period of 385 to 397 days).

### Sampling

We calculated sample size using ENA for SMART 2011” software^1^. We estimated that a total of 5,086 people from around 759 homes would be needed in each HZ. We considered a CMR of 0.9 deaths/10 000/day, recall period of 365 days, design effect of 2, expected household size of 6.7 and non-response rate of 12%. These parameters were informed by a 2017 survey in Walikale [6]. Additionally, we considered a precision of 0.22 with 95% confidence interval (95% CI; alpha error = 0.05).

### Sampling procedures

We planned to interview 19 households in 40 clusters (in each HZ). In the first stage, we selected 40 clusters from a list of villages and neighborhoods with the probability of selection being proportional to the population size of the village. For each cluster, satellite images and local health areas maps were used to identify polygons representing inhabited areas. We used images from the 30 of July 2025 within the Earth Resources Observation and Science archives of the U.S. Geological Survey (Landsat 8-9 OLI/TIRS C2 L1) .

Within each cluster polygon, four GPS points were randomly selected as starting points for household inclusion. From each starting point four to five households were selected based on proximity (i.e. next closest house door).

### Data collection procedures

During the survey preparation, the purpose of the survey was explained to key authorities and community leaders/groups and verbal authorization was obtained from them before visiting households.

Data were collected using an electronic questionnaire with KoBo [7] in a mobile data collection device. The variables were age and sex of household members, departure and arrival dates for all members, cause of death (as reported by head of household) and date of deaths, vaccination status for measles containing vaccine (MCV) (children aged 6 to 59 months), diphtheria, tetanus, and pertussis (DTP) vaccine (children aged 12 to 23 months), pregnancy status and outcome, recent morbidity and health seeking behavior in the household. When the head of the household could not recall an exact date, an event calendar was used to confirm that the event occurred within the recall period and to estimate the month in which occurred (in these cases dates were assigned as the 15^th^ of the month). The questionnaire did not specifically ask about conflict related deaths. Many violent deaths were initially classified as ‘other’ with further detail provided as free text comments. From this additional information we re-classified deaths as likely to be conflict related when the comments revealed the person “died in the war”, or cause of death was due to shootings or shelling. We defined pregnancy outcomes as: “still pregnant”: the woman was still pregnant at the time of the interview; “liveborn-infant still alive”: the pregnancy ended with the birth of an alive infant, who was still alive at the time of the interview; “early pregnancy loss”: the expulsion or loss of an embryo or fetus without signs of life at less than 28 weeks of estimated gestational age; “stillbirth”: any pregnancy, with estimated gestational age more than 27 weeks, ending with the death of the fetus (before birth); “Liveborn - infant subsequently died”: the pregnancy ended with the birth of an infant who breathed at birth but died after (any time before the interview.

A rapid nutritional assessment was conducted on children aged 6 to 59 months who were present at the time of the interview. The assessment consisted of a check for the presence of pitting oedema and measuring the mid upper arm circumference (MUAC) with MUAC strips. Nutritional status is not included in this article, but indicators are presented in Supplementary material.

### Data analysis

Data management and analysis was conducted using R version 4.4.0. The cluster design was taken into account by using the survey package [8].

Categorical variable indicators (i.e. sex) are presented as proportions with 95% confidence intervals (CI). Continuous variables (i.e. age) are presented as means with associated standard deviations, if normally distributed, or as medians with associated 25^th^ and 75^th^ interquartile ranges (IQR), if not normally distributed. Some continuous variables are summarised in categories (e.g. age-groups) and presented accordingly. Estimates of actual design effect (DEFF) were also calculated for each variable and those with effects greater than 1 are reported.

The crude mortality rates (CMR) and under 5 mortality rates (U5MR) were estimated based on deaths per 10,000 persons per day. The person-time was calculated by summing the exact number of time units that each household member spent in the household during the recall period [6].

### Ethical approval

The study protocol was approved by MSF Ethics Review Board (ERB) and the North Kivu Provincial Ethics Committee in Goma (ethical approval number: CNES 015/DPNK/160PM/2026).

In each selected household, the interviewing teams explained the purpose of the survey to the head of the household in the language they were familiar with (Kinyarwanda or Swahili) and informed verbal consent was requested and documented in the electronic questionnaire through an interviewer declaration. A participant information sheet with these explanations was also provided. Interviewers explained that everyone approached for the survey was completely free to participate or not, and that everyone was offered the opportunity to refuse participation in the survey at any time (even after the questionnaire has started) without penalty and no incentives or inducements were provided to any respondents.

## Results

### Survey inclusion

In Mweso, 641 households and 4,431 individuals were included in the analysis, while in Walikale, 704 households and 5,172 individuals were included. Table 1 describes visited, absent, and non-consenting households. An additional cluster was visited in Mweso as the target number of households could not be reached in several clusters due to security and logistical issues.

In Mweso, the mean household size on the day of the survey was 6.35 (standard deviation: 2.6) and in Walikale, it was 6.99 (standard deviation: 3.1).

Displacement was reported by 12.4% (CI: 9.9–15.0%) of Mweso households and 4.8% (CI: 3.2–6.4%) of Walikale households.

**Table 1:**
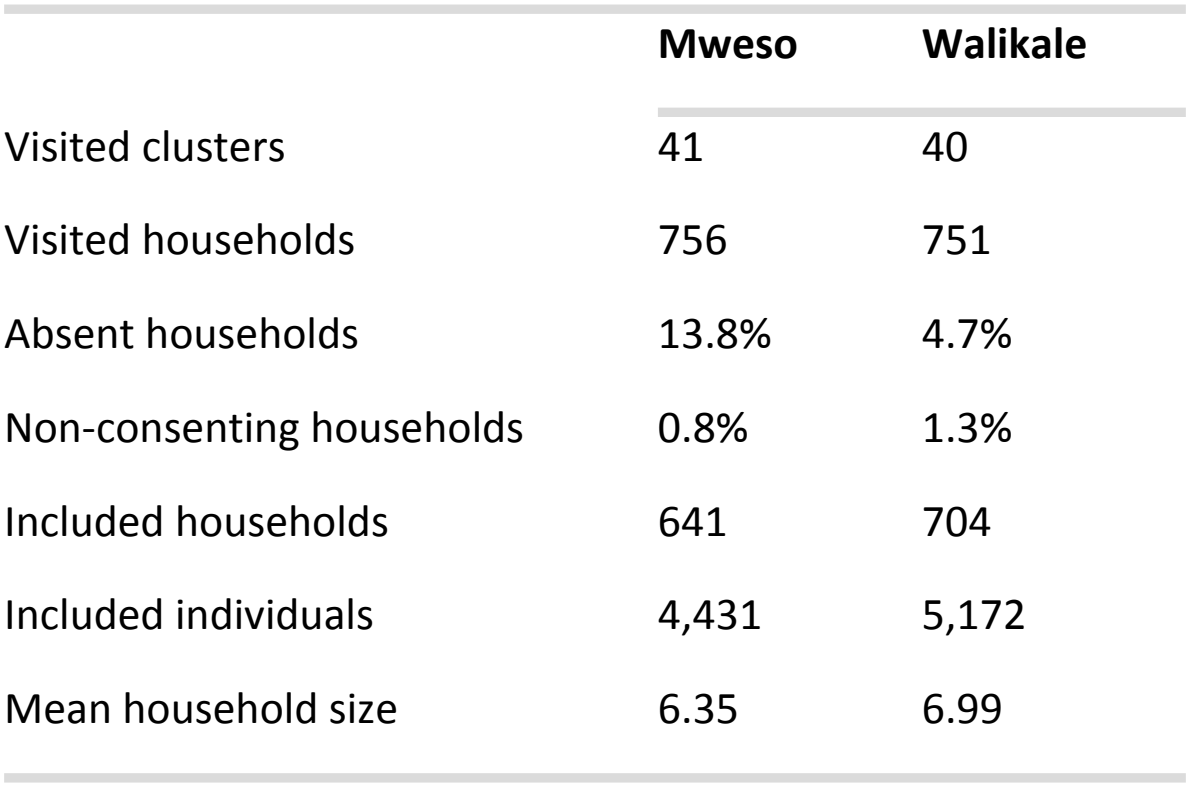
Summary of clusters and households visited and included, Mweso and Walikale Mortality and health surveys, Nord-Kivu, 2026.

### Demographic information

In Mweso, the median age of individuals inlcuded was 14 years (Q1–Q3: 7–26). Children under five years of age accounted for 16.6% (CI: 15.5–17.7%) of the surveyed population. Females accounted for 52.3% (CI: 50.8–53.8%) of the surveyed population.

In Walikale, the median age of surveyed individuals was 14 years (range: 0–93; Q1–Q3: 7–26). Children under five years of age accounted for 17.0% (CI: 15.9–18.0%) of the surveyed population. Females accounted for 51.1% (CI: 49.7–52.5%) of the surveyed population.

The age and sex distributions for each HZ are shown in Figure 1 below and presented in Supplementary materials (Table S1).

**Figure 1:**
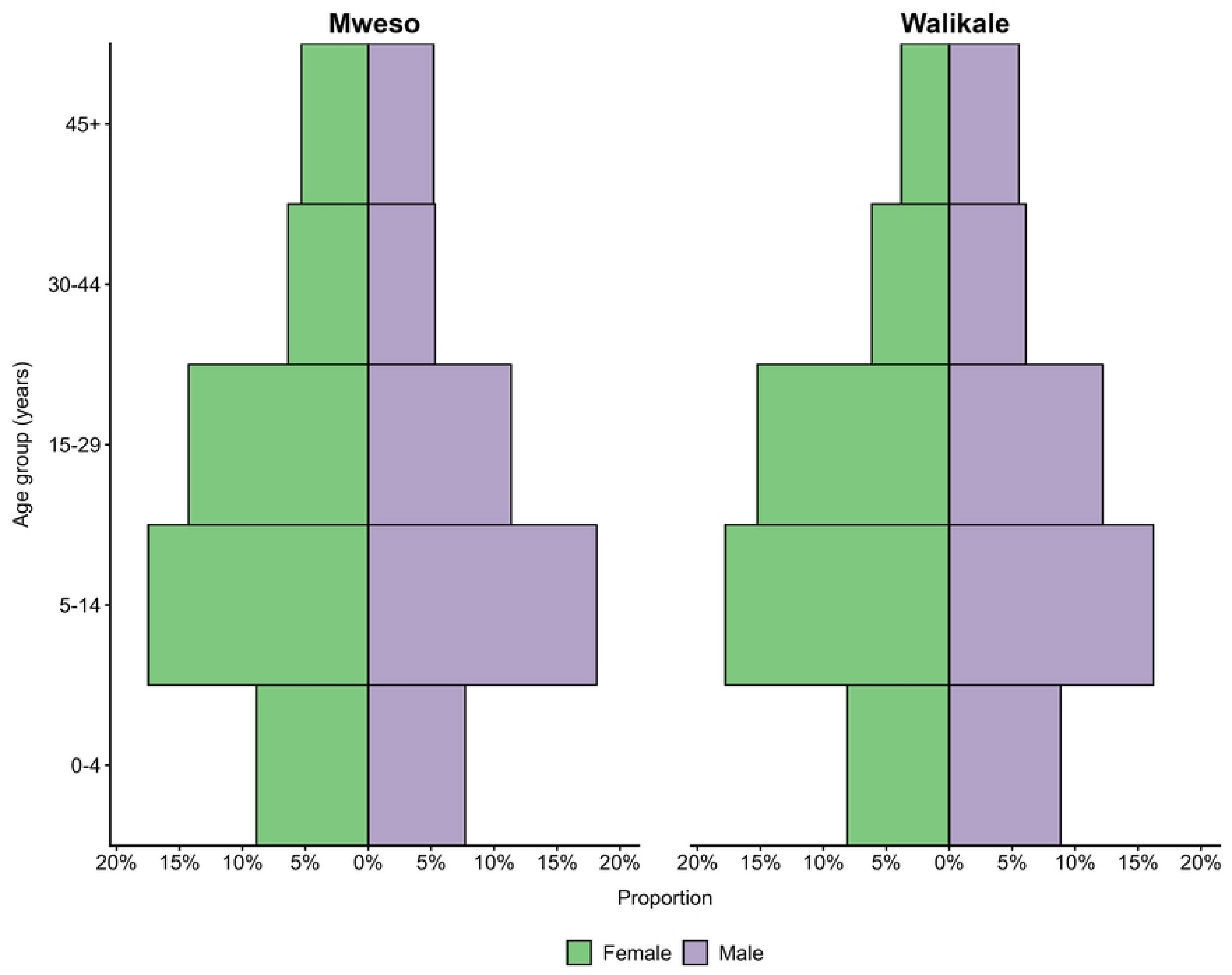
Age pyramid of survey populations, Mweso and Walikale Mortality and health surveys, Nord-Kivu, 2026.

### Mortality

During the recall period, 134 deaths were identified In Mweso, and 77 in Walikale. Crude mortality-rate (CMR) and under-five mortality-rate (U5MR) were higher in Mweso than in Walikale, CMR were 0.91 (CI: 0.73–1.09) and 0.40 (CI: 0.30–0.51) deaths/10,000 persons/day, respectively, while U5MR were 1.56 (CI: 1.02–2.11) and 0.77 (CI: 0.36–1.17; DEFF = 1.61) deaths/10,000 persons/day, respectively. CMR in internally displaced people (IDP) were 1.39 (0.55–2.23) and 0.41(0.31–0.52), respectively (Table 2). Mortality rates by sex are presented in Table 2.

**Table 2:** Summary of mortality rates, Mweso and Walikale Mortality and health surveys, Nord-Kivu, 2026.

|  | **Mweso** | **Walikale** |
|---|---|---|
| CMR | 0.91 (0.73–1.09; DEFF = 1.26) | 0.40 (0.30–0.51; DEFF = 1.26) |
| Under-5 mortality rate | 1.56 (1.02–2.11; DEFF = 1.05) | 0.77 (0.36–1.17; DEFF = 1.61) |
| Female CMR | 0.72 (0.53–0.91; DEFF = 0.93) | 0.34 (0.22–0.46; DEFF = 1.08) |
| Male CMR | 1.10 (0.79–1.41; DEFF = 1.47) | 0.47 (0.31–0.63; DEFF = 1.21) |
| IDP household | 1.39 (0.55–2.23; DEFF = 1.57) | 0.41(0.31–0.52; DEFF 1.26) |
| Non-IDP household | 0.86 (0.68–1.04; DEFF = 1.22) | NA – no deaths among IDPs |

The most frequently reported cause of death in both HZs was fever/malaria, accounting for 27.4% (CI: 18.7–36.2%) of deaths in Mweso and 20.2% (CI: 9.6–30.9%) of deaths in Walikale. In Mweso, the second most frequently reported cause of death was violence, which was responsible for 22.3% (CI: 10.6–34%) of deaths. No violent deaths were reported in Walikale. After malaria, the most frequently reported causes of deaths in Walikale were diarrhoea and respiratory disease (Table 3).

**Table 3:**
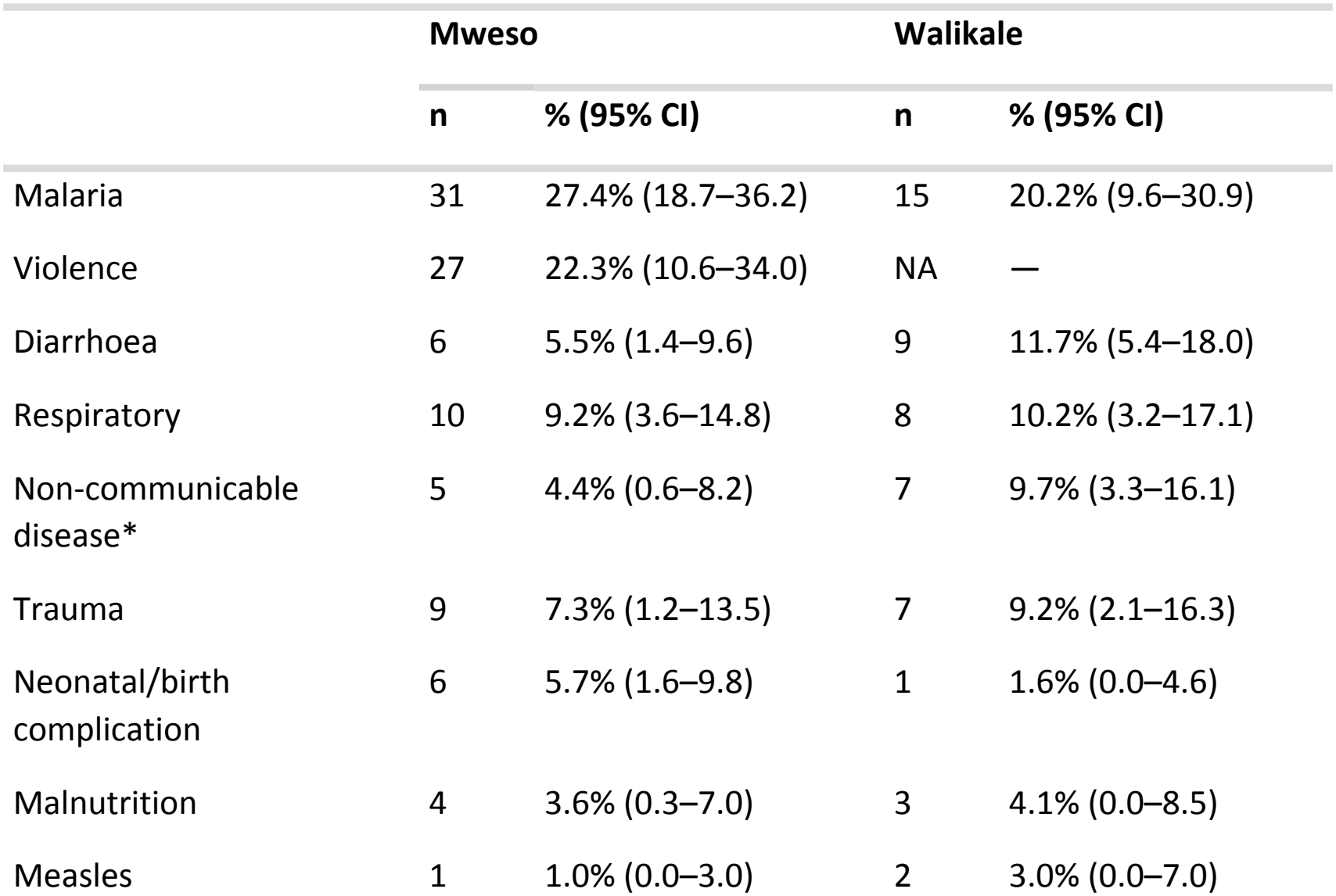
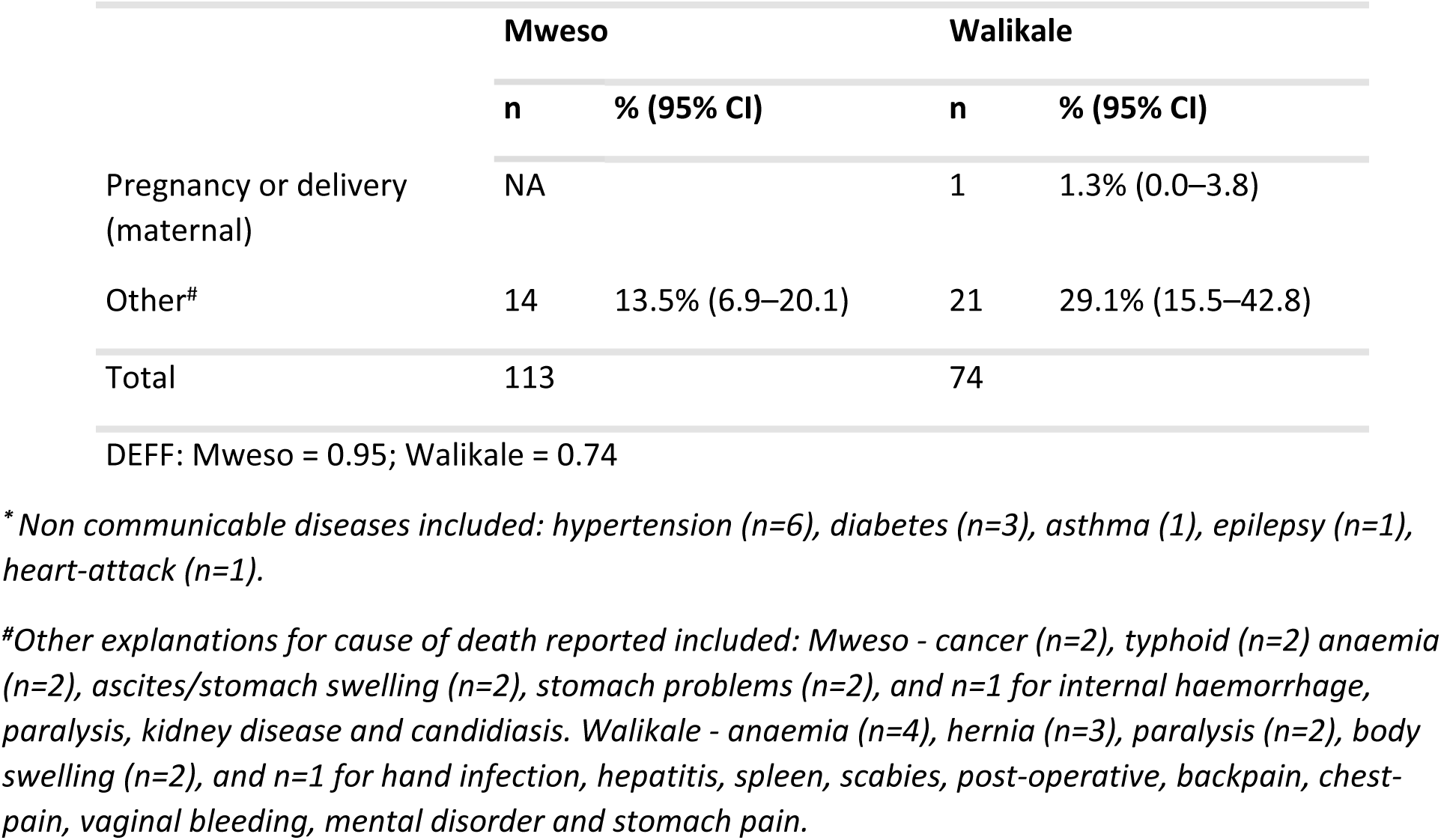
Causes of death, Mweso and Walikale Mortality and health surveys, Nord-Kivu, 2026.

|  | **Mweso** |  | **Walikale** |  |
|  | **n** | **% (95% CI)** | **n** | **% (95% CI)** |
|---|---|---|---|---|
| Malaria | 31 | 27.4% (18.7–36.2) | 15 | 20.2% (9.6–30.9) |
| Violence | 27 | 22.3% (10.6–34.0) | NA | — |
| Diarrhoea | 6 | 5.5% (1.4–9.6) | 9 | 11.7% (5.4–18.0) |
| Respiratory | 10 | 9.2% (3.6–14.8) | 8 | 10.2% (3.2–17.1) |
| Non-communicable disease* | 5 | 4.4% (0.6–8.2) | 7 | 9.7% (3.3–16.1) |
| Trauma | 9 | 7.3% (1.2–13.5) | 7 | 9.2% (2.1–16.3) |
| Neonatal/birth complication | 6 | 5.7% (1.6–9.8) | 1 | 1.6% (0.0–4.6) |
| Malnutrition | 4 | 3.6% (0.3–7.0) | 3 | 4.1% (0.0–8.5) |
| Measles | 1 | 1.0% (0.0–3.0) | 2 | 3.0% (0.0–7.0) |
|  | **Mweso** |  | **Walikale** |  |
|  | **n** | **% (95% CI)** | **n** | **% (95% CI)** |
| Pregnancy or delivery (maternal) | NA |  | 1 | 1.3% (0.0–3.8) |
| Other<sup>#</sup> | 14 | 13.5% (6.9–20.1) | 21 | 29.1% (15.5–42.8) |
| Total | 113 |  | 74 |  |

DEFF: Mweso = 0.95; Walikale = 0.74
*<sup>**\***</sup> Non communicable diseases included: hypertension (n=6), diabetes (n=3), asthma (1), epilepsy (n=1), heart-attack (n=1).*
*<sup>**#**</sup>Other explanations for cause of death reported included: Mweso - cancer (n=2), typhoid (n=2) anaemia (n=2), ascites/stomach swelling (n=2), stomach problems (n=2), and n=1 for internal haemorrhage, paralysis, kidney disease and candidiasis. Walikale - anaemia (n=4), hernia (n=3), paralysis (n=2), body swelling (n=2), and n=1 for hand infection, hepatitis, spleen, scabies, post-operative, backpain, chest-pain, vaginal bleeding, mental disorder and stomach pain.*

Among all deaths identified in Mweso, 15.5% (CI: 5.0–26.0%) were directly linked to the conflict. Among the 22-conflict related deaths, 21 were male, and 17 were aged 15 years or older. Six of these deaths were reported as “died in the war”, 14 due to shooting and 6 due to shelling. Four further violent deaths were reported as being ‘assassinations’, we didn’t include these as conflict related deaths, although they may indeed have been.

Among children under 5 years of age, fever/malaria was the most frequently reported cause of death in both HZ, accounting for 42.8% (CI: 23.3–62.4%) of deaths in Mweso and 31.9% (CI: 12.1–51.7%) of deaths in Walikale. In Mweso, malaria was followed by peripartum deaths and respiratory disease as the most frequently reported causes of deaths. In Walikale, malaria was followed by diarrhoea and respiratory disease (Table 4).

**Table 4:** Reported cause of death by age, Mweso and Walikale Mortality and health surveys, Nord-Kivu, 2026.

|  | **Mweso** |  | **Walikale** |  |
|  | **n** | **% (95% CI)** | **n** | **% (95% CI)** |
|---|---|---|---|---|
| **Under 5** |  |  |  |  |
| Fever/ malaria | 13 | 42.8% (23.3–62.4) | 7 | 31.9% (12.1–51.7) |
| Diarrhoea | 2 | 5.6% (0.0–13.1) | 5 | 23.2% (8.9–37.5) |
| Neonatal/birth complication | 6 | 20.1% (6.8–33.5) | 1 | 5.2% (0.0–15.4) |
| Respiratory | 2 | 7.4% (0.0–17.1) | 3 | 12.3% (0.0–26.3) |
| Malnutrition | 2 | 6.3% (0.0–15.0) | 2 | 9.0% (0.0–20.4) |
| Trauma | 2 | 5.9% (0.0–13.8) | 1 | 4.4% (0.0–12.7) |
| Violence | 2 | 5.7% (0.0–13.3) | NA | — |
| Measles | NA | — | 1 | 4.6% (0.0–13.8) |
| Other | 2 | 6.1% (0.0–14.0) | 2 | 9.5% (0.0–22.2) |
|  | 31 |  | 22 |  |
| **5 years and over** |  |  |  |  |
| Violence | 25 | 28.8% (15.3–42.3) | NA | — |
| Fever/ malaria | 18 | 21.4% (12.1–30.7) | 8 | 15.2% (4.9–25.6) |
| Non-communicable disease | 5 | 6.2% (1.0–11.3) | 7 | 13.9% (4.6–23.1) |
| Trauma | 7 | 7.9% (0.5–15.3) | 6 | 11.3% (1.8–20.7) |
| Respiratory | 8 | 9.9% (3.1–16.6) | 5 | 9.2% (1.1–17.4) |
| Diarrhoea | 4 | 5.4% (0.2–10.7) | 4 | 6.7% (0.0–13.6) |
| Malnutrition | 2 | 2.6% (0.0–6.1) | 1 | 2.0% (0.0–6.0) |
| Measles | 1 | 1.4% (0.0–4.2) | 1 | 2.2% (0.0–6.6) |
| Pregnancy or delivery | NA | — | 1 | 1.9% (0.0–5.6) |
| Other | 12 | 16.4% (6.9–25.9) | 19 | 37.6% (22.9–52.3) |
|  | 82 |  | 52 |  |

DEFF: Mweso = 0.83; Walikale = 0.65

Cause-specific mortality rates differed between the two health zones. For malaria, the mortality rate was 0.209 deaths per 10,000 persons per day (95% CI: 0.132–0.286) in Mweso, compared with 0.078 (95% CI: 0.031–0.126) in Walikale; the 95% confidence intervals did not overlap. For violence, the mortality rate was 0.17 deaths per 10,000 persons per day (95% CI: 0.06–0.28) in Mweso, while no deaths due to violence were observed in Walikale. For the other cause-specific mortality rates, the confidence intervals overlapped between the two areas (figure 2). If we exclude violence specific mortality, the CMR for Mweso was 0.74 (CI: 0.60-0.89) deaths/10,000 persons day. Information on place of death is presented in Supplementary materials (Table S2).

**Figure 2:**
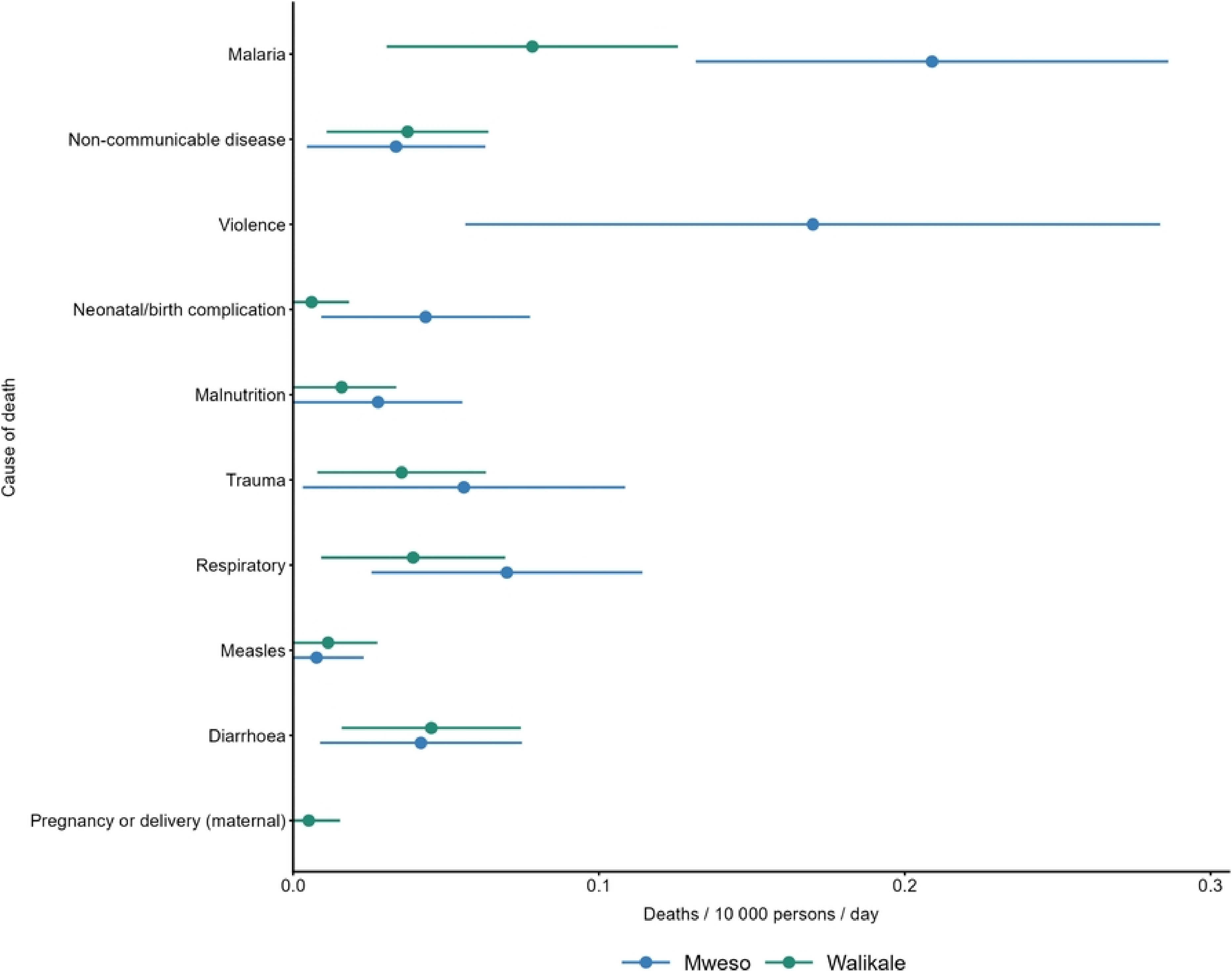
Cause specific mortality rates, Mweso and Walikale Mortality and health surveys, Nord-Kivu, 2026.

### Pregnancy status and outcome

Pregnancy outcomes for women reporting pregnancy during recall period are presented in table 6, 13.7% and 12.9% of pregnancies In Mweso and Walikale respectively had resulted in a pregnancy loss (early loss or stillbirth). Other details on pregnancy and outcomes are presented in Supplementary materials.

**Table 6:** Outcome of pregnancies during the recall period, Mweso and Walikale Mortality and health surveys, Nord-Kivu, 2026.

|  | **Mweso** |  | **Walikale** |  |
|  | **n** | **% (95% CI)** | **n** | **% (95% CI)** |
|---|---|---|---|---|
| Still pregnant | 43 | 44.7% (34.0–55.4) | 63 | 47.1% (39.0–55.1) |
| Liveborn - infant still alive | 34 | 35.8% (26.2–45.4) | 54 | 40.1% (32.0–48.2) |
| Early pregnancy loss | 6 | 6.1% (1.7–10.5) | 15 | 10.6% (6.2–15) |
| Stillbirth | 7 | 7.6% (1.7–13.4) | 3 | 2.3% (0.0–4.8) |
| Liveborn - infant subsequently died | 5 | 5.9% (0.1–11.7) | NA | — |
|  | 95 |  | 135 |  |

DEFF: Mweso = 0.83; Walikale = 0.72

### Main morbidities

Fever/malaria was the most frequently reported morbidity in both HZs (for the last person ill in each household), representing 62.0% of reported illness episodes in Mweso and 57.9% in Walikale. Diarrhoea was the second most common condition, with similar proportions in Mweso and Walikale. Notable differences were observed for measles, which was reported more frequently in Walikale, and respiratory illness, which was higher in Mweso (Figure 3).

**Figure 3:**
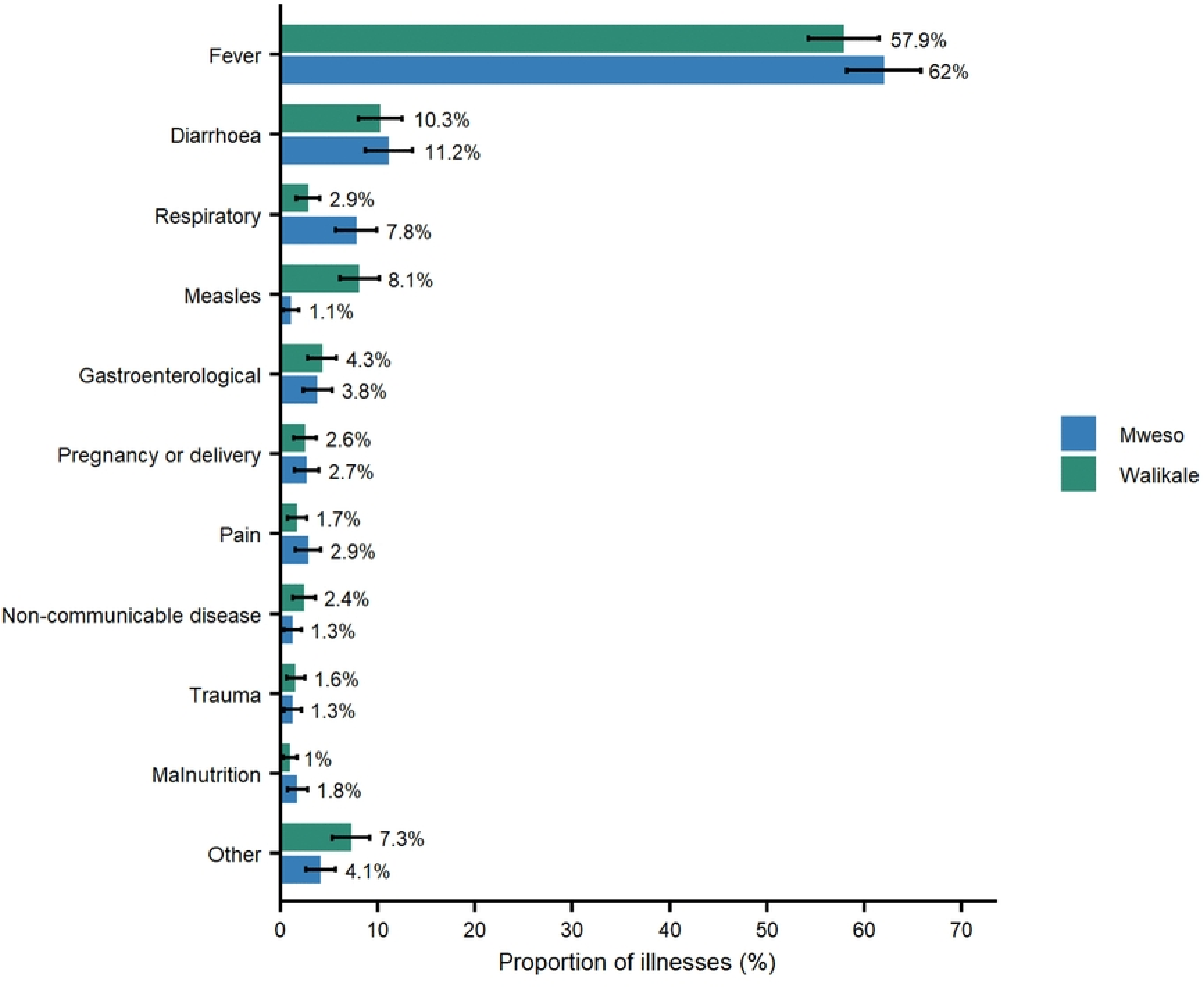
Cause of illness of the last person ill in the household, Mweso and Walikale Mortality and health surveys, Nord-Kivu, 2026. *Non communicable diseases included: hypertension (11), diabetes (n=6), asthma (n=2), rheumatism (n=5), stroke (n=1) **#**Other included: Mweso - skin infection (n=5), paralysis (n=3), candidiasis (n=2), epilepsy (n=2), vertigo (n=2), and n=1 for abscess, cancer, disability, eye infection, haemorrhage, haemorrhoids, hormonal problems, leg swelling, mental health, sexually transmitted disease and urinary tract infection; Walikale - hernia (n=8), abscess (n=3), skin (n=7), vertigo (n=3), renal (n=2), sorcery (n=2), unspecified infection (n=2), epilepsy, menorrhagia, jaundice, weakness, paralysis, STI, meningitis, UTI, conjuctivitis, prostate, blood problem, oedema, post-operative complications (n=2), and n=1 for filariasis, radiotherapy, mental health, abdominal swelling, weight-loss/loss of appetite and swollen legs.

### Health seeking behaviour

Care was sought for the last unwell person in the household at a medical facility (hospital, health centre, or primary care unit) at some stage of the illness (i.e. either the first facility visited or the second) in 69.9% (CI: 66.3–73.4%) of Mweso households, and 57.6% (CI: 54–61.3%) of Walikale households.

The first place care was sought was a medical facility in 25.7% (CI: 19.7***–***31.8%) of Mweso households, and 34.3% (CI: 29.2***–***39.5%) of Walikale households.

Details on where care was first sought and time to care seeking are provided in Supplementary materials (Table S3 and S4).

In households where care was not initially sought in a medical facility, the reasons are noted in Table 14. Seeking care in a pharmacy was the most frequently reported reason in both areas. Details on these reasons are provided in Supplementary materials

### Vaccination coverage

Data on vaccination status against measles among children aged 6–59 months was available for 630 of children in Mweso, and for 770 children in Walikale. Receipt of at least one dose of MCV was reported (either confirmed by card or based on verbal report only) for 86.9% (CI: 83.3–90.6%) in Mweso, and 79.0% (CI: 75.0–82.9%) in Walikale. Data on DTP vaccination status among children aged 12–23 months was reported for 114 children in Mweso, and 152 children in Walikale. The proportion of children reported as having received at least one DTP vaccine was 90.7% (CI: 84.6–96.7%) in Mweso, and 82.9% (CI: 77.0–88.7%) in Walikale. Further details on vaccination status are presented in Supplementary materials.

**Figure 4:**
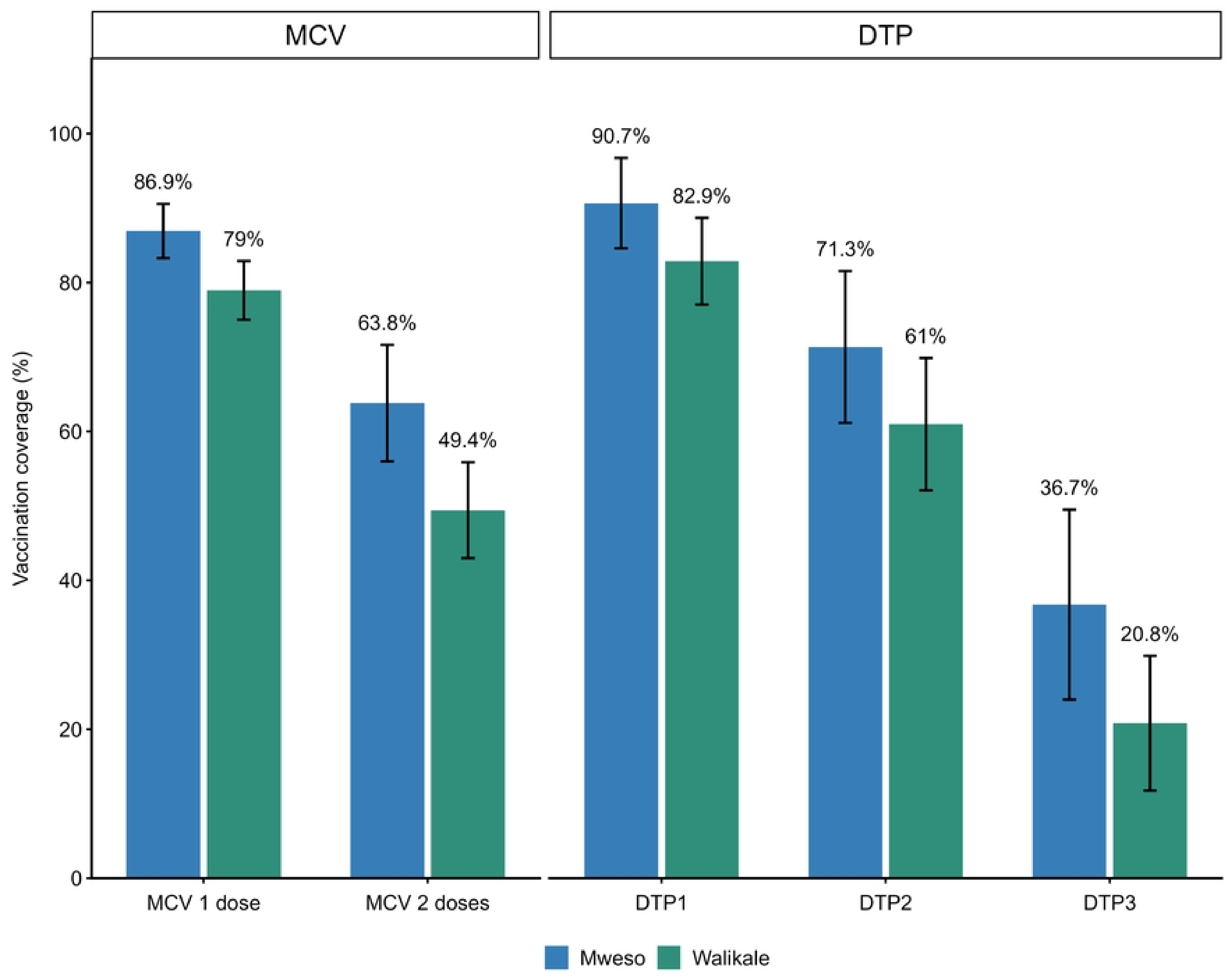
Proportion of children vaccinated against measles (6 to 59 months) and DTP (12 to 23 months) (by card or verbal report) by dose, Mweso and Walikale Mortality and health surveys, Nord-Kivu, 2026.

## Discussion

This study provides important population-level evidence on mortality and health indicators in two conflict-affected HZs of North Kivu. These findings highlight the stark reality of the humanitarian crisis that has affected these areas for more than 20 years. They provide critical indicators (i.e. baseline mortality rates, main morbidities, pregnancy outcomes, health seeking behaviors and vaccination coverage) to inform interventions including the current Ebola disease Outbreak response and to better understand the impact of this outbreak [4,9]. In both HZs, reported fever or malaria was the leading reported cause of death. In Mweso, the large proportion of deaths attributed to violence further illustrates how conflict exacerbates existing vulnerability.

The study found that crude mortality rate (CMR) and under-five mortality rate (U5MR) in Mweso were above emergency thresholds. According to humanitarian standards an emergency should be declared when the crude mortality rate among a given population is at least two times greater than its “normal” value [10,11]. There is little recent published evidence from this region which limits the availability of baseline CMR for comparison. A recent regional survey in North and South Kivu provinces estimated the joined CMR to have rose from 0.38 to 0.74 deaths/10,000 /day [12]. If we considering this recent study or the World Bank estimates (crude death rate in the DRC at 8 deaths per 1,000 population per year, corresponding to approximately 0.2 deaths per 10,000 people per day [13]) the CMR found by our study in Mweso exceeded the emergency threshold. In Walikale, although the CMR in our current study (0.40 deaths/10,000 persons/day, CI: 0.30–0.51) has improved since previous surveys in 2013 (CMR: 1.4 deaths/10,000 persons/day (CI: 1.2–1.7) and in 2017 (0.98 deaths/10,000 persons/day, CI: 0.78-1.2) [6,9], considering the 95% CI upper-bound of the current Walikale estimates, the threshold was also exceeded (considering the World Bank estimate).

In Mweso, more than one-fifth of all deaths were attributed to violence, this figure is higher than the 6.6% of violent deaths found by the recent regional survey in North and South Kivu [12]. Mweso has been one of the main areas of North Kivu affected by active conflict in recent years, and the situation deteriorated further following the M23 offensive across North and South Kivu in early 2025. No violence-related deaths were identified in Walikale, this area was not spared from insecurity or the broader effects of the M23 offensive, but it experienced less front-line conflict during the survey recall period. The high percentage of displaced households found in this study (12.4% and 4.8% in Mweso and Walikale respectively), reflects the subsequent layer of human tragedy in these areas [14,15], which is also reflected by the high CMRs reported in displaced populations. These indicators reflect the humanitarian crisis unfolding in this region before the declaration of the recent EVD outbreak. EVD outbreak response activities must consider the broader humanitarian and health crisis, rather than focusing exclusively on Ebola.

After excluding the violence related deaths in Mweso, the CMR remained higher in Mweso (0.74 (CI: 0.60-0.89) deaths/10,000 persons/day) than in Walikale (0.41 (CI: 0.29-0.51 deaths/10,000 persons/day), with no overlap between the 95% confidence intervals. These indicators provide a reliable range of CMR that could be extrapolated to other areas in Eastern DRC. Understanding of baseline CMR can be crucial for the design of EVD response activities (e.g. to assess the performance of mortality surveillance systems, by providing an indication of the number of deaths expected in these areas) and to assess the excess mortality potentially attributed to EVD.

Fever/malaria was the most frequently reported cause of death and morbidity in both HZs, similarly to what was found by the North and South Kivu survey, which also identified fever/malaria as the leading cause of household-reported mortality [12]. Ensuring uninterrupted availability of malaria diagnostics and treatment, and prevention and control activities should be a priority for health programing in this area. Additionally, the high incidence of malaria in Eastern DRC [17] poses enormous challenges for EVD case identification as both diseases may initially present with similar non-specific symptoms [18]. EVD case definitions in these areas should not solely rely on symptomatology but also consider epidemiological risk factors. Furthermore, rapid diagnostic capacity to rule out EVD and reduce infection risk and treatment delays for non-EVD patients remain a high priority for EVD outbreak response.

The high percentage of pregnancy loss reported by this study (13.7% and 12.9% of pregnancies In Mweso and Walikale respectively) underscore the need to ensure access to high-quality maternity care in these areas. Furthermore, this may lead to many women being classified as suspect EVD cases, delaying pregnancy care. This percentage is similar to what has been previously reported in the area [19] and warrants attention in the pregnancy related aspects of EVD case definitions. In DRC EVD epidemic 2018-2020 approximately 85% of pregnant women isolated for EVD testing were non-cases [20].

Isolation of non-EVD cases in EVD treatment centres supposes a risk of EVD contamination and increased risk of poor maternal/fetal outcome due to delayed access to care and treatment. Case classification should not be only based on spontaneous abortion criteria, other epidemiological risks factors and clinical features (i.e. evolution of the illness and whether this is consistent with EVD versus an obstetric complication) should be considered.

Understanding health-seeking behavior is central to EVD preparedness and response, as it strongly influences transmission dynamics [21]. Fear, mistrust, delayed care-seeking, and informal or traditional care can prolong outbreaks [22], particularly in fragile and conflict-affected environments[23]. Understanding care-seeking under normal conditions can inform surveillance, case management, infection prevention and control, risk communication and community engagement [24].

The percentage of sick family members seeking care (at a medical facility) in both areas is very similar to what was found in the 2017 survey in Walikale and means that an important percentage of community members continue not to attend medical facilities when sick, despite the availability of free (MSF-supported) medical care. It is possible that non-seeking of care in medical facilities is even more frequent in other areas of Eastern DRC, where free care is less available.

In both areas, the most reported reason for not seeking initial care at a medical facility was the purchase of medicines from a pharmacy or market, followed by attending a traditional practitioner. Similar behaviors were documented in the 2017 Walikale survey, suggesting that this is an established pattern of care-seeking [6]. Self-care and over-the-counter treatment may be appropriate for mild illness in contexts where formal care is distant, overcrowded, or difficult to access [21,24,25]. At the same time, reliance on pharmacies or informal medicine markets may delay appropriate care for more serious illness and may also delay case detection in EVD outbreaks. EVD response activities such as active case search or infection prevention and control should consider that pharmacies and traditional practitioners are often the first point of contact for sick individuals [26].

The MCV coverage has improved in Walikale with regard to the previous 2017 survey (79.0%, CI: 75.0– 82.9% vs 67%, CI 61—73%), but remains, in both HZs, below the 95% target [27]. DTP1 coverage in both areas (91% and 83%, in Mweso and Walikale respectively) was broadly in line with the 2024 DRC national estimate of 82%, but DTP3 coverage (37% and 21% in Mweso and Walikale respectively) was substantially lower than the national estimate of 65% [28]. Although malaria was the most reported illness and cause of death, collectively respiratory tract infections, diarrheic diseases, and measles, represented a substantial disease burden. Given that many of these conditions are vaccine-preventable, our findings on the insufficient vaccine coverage reinforce the importance of improving routine immunization. WHO recommends that routine immunization services be sustained during EVD outbreaks whenever it can be delivered safely and, where services are disrupted, they should be rapidly restored to prevent further morbidity and mortality and mitigate the risk of secondary outbreaks of vaccine preventable diseases [29–31].

### Limitations

Several limitations should be considered when interpreting these findings. Some villages were excluded from the survey area in advance, and some selected clusters were replaced for security reasons, which may have introduced selection bias if excluded areas had different mortality profiles. Survival bias is also possible, as households in which all members died, or where surviving members dispersed, would not have been available for inclusion. Finally, most variables relied on verbal report by the head of household, making the study vulnerable to recall and reporting bias, particularly given the long recall period for mortality.

## Conclusion

Conducted shortly before the emergence of Ebola in the region, this survey captures the underlying health and humanitarian crisis in two health zones in Eastern DRC at risk of Ebola transmission. Humanitarian and health response activities should be grounded on a deep understanding of the context, including historical, social, political and health factors. The findings of this study provide robust population health indicators that can be practically and operationally used to design and implement health related activities, including EVD outbreak preparedness and response, in these areas, and in other HZs in Eastern DRC, where reliable indicators are lacking.

The high crude and under-five mortality rates, and the high percentage of violence and fever/malaria related deaths reflect the combined impact of active conflict, displacement, disrupted livelihoods, poor living conditions, and reduced access to timely healthcare. In the midst of the current EVD crisis in Eastern DRC, this article is a timely and critical reminder of the complexity of the context where this outbreak is unfolding, a wider crisis that has lasted too long. EVD response activities should not occur in isolation of a wider humanitarian response urgently needed by these populations.

## Data Availability

Given the sensitive nature of the study, the data are not publicly available. Requests for access may be submitted to the corresponding author and will be considered on a case-by-case basis.

## Acknowledgements

The authors are deeply appreciative of the study participants for their time and participation. We would also like to thank the colleagues who worked on data collection.

## Declarations

### Ethics approval and consent to participate

The study protocol was reviewed and approved by the North Kivu Provincial Ethics Committee in Goma with the ethical approval number: CNES 015/DPNK/160PM/2026 and by the Médecins Sans Frontières Ethics Review Board (ID: ERB 2581). Informed consent was obtained prior to participation, and confidentiality was maintained throughout the study. For participants who were unable to read or were illiterate, the consent form was reviewed in the presence of a witness. When participants were unable to provide informed consent independently, consent was obtained from a parent or legal guardian.

### Authors’ contributions

Conceptualization and methodology: Mitima Jean-Marie Limenyande (MJML), Marcelo Fernandez (MF), Yulia Filina (YF), Abdou Musengetsi (AM), Bertin Wenga (BW), Luhembwe Salumu (LS), Lindsay Bryson (LB), Antonio Isidro Carrion Martin (AICM).

Methodology: MJML, Placide Busara (PB). Investigation: MJML and AICM.

Data curation: MJML, Eve Robinson (ER) and AICM.

Formal analysis: MJMl, ER and AICM.

Writing-original draft: MJML.

Writing-review and editing: MJML, MF, YF, AM, PB, BW, LS, Michael Adeyemi Lawal (MAL), Aula Abbara (AA), LB, and AICM.

## References

1. WHO. Ongoing outbreak in the Democratic Republic of the Congo | WHO | Regional Office for Africa [Internet]. [cited 2026 Nov 29]. Available from: https://www.afro.who.int/health-topics/ebola-disease/outbreak-drc-26

2. André E, Ssengooba W, Berner-Rodoreda A, Bahizire E, Skordis J, Ngabonziza JCS, Fröschl G, Yazdanpanah Y, Liesenborghs L, Bassat Q, Ismail K, Vlieghe E, Waroux OLP de, Schreijer A, Simonian G, Grais R, Fall IS, Piot P, Mbala-Kingebeni P. Urgent call for an Ebola truce in DR Congo. The Lancet. 2026 Jun 20;407(10547):2498–9. doi:10.1016/S0140-6736(26)01102-5 PubMed PMID: 42248157.

3. Okingo RL, Iroungou BA, Valdano E. Estimating the introduction risk and sustained transmission of the Ebola Bundibugyo outbreak 2026 in the Democratic Republic of Congo. J Travel Med. 2026 Jun 22;taag057. doi:10.1093/jtm/taag057

4. Kavulikirwa OK, Sikakulya FK. Recurrent Ebola outbreaks in the eastern Democratic Republic of the Congo: A wake-up call to scale up the integrated disease surveillance and response strategy. One Health. 2022 Jun 1;14:100379. doi:10.1016/j.onehlt.2022.100379

5. Spiegel P, Sheik M, Gotway-Crawford C, Salama P. Health programmes and policies associated with decreased mortality in displaced people in postemergency phase camps: a retrospective study. The Lancet. 2002 Dec 14;360(9349):1927–34. doi:10.1016/S0140-6736(02)11915-5

6. Robinson E, Crispino V, Ouabo A, Soung Iballa FB, Kremer R, Serbassi ME, van Lenthe M, Carrion Martin AI. Mortality and health survey, Walikale, Democratic Republic of the Congo, 2017: an example of the use of survey data for humanitarian program planning. Confl Health. 2019 Nov 21;13(1):56. doi:10.1186/s13031-019-0232-y

7. KoboToolbox. KoBoCollect [Internet]. 2025 Sep. Available from: https://kobotoolbox.org/

8. Novomestky F. cluster.datasets: Cluster Analysis Data Sets [Internet]. 2013 [cited 2026 Sep 8]. Available from: https://cran.r-project.org/web/packages/cluster.datasets/index.html

9. Carrión Martín AI, Bil K, Salumu P, Baabo D, Singh J, Kik C, Lenglet A. Mortality Rates above Emergency Threshold in Population Affected by Conflict in North Kivu, Democratic Republic of Congo, July 2012–April 2013. PLoS Negl Trop Dis. 2014 Sep 18;8(9):e3181. doi:10.1371/journal.pntd.0003181 PubMed PMID: 25233090; PubMed Central PMCID: PMC4169374.

10. 10. Interpreting and using mortality data in humanitarian emergencies. Humanitarian Practice Network [Internet]. [cited 2026 Jul 21]. Available from: https://odihpn.org/en/publication/interpreting-and-using-mortality-data-in-humanitarian-emergencies/

11. Weissman F. Mortality emergency threshold: A case for revision | msf-crash.org [Internet]. [cited 2026 Oct 1]. Available from: https://msf-crash.org/en/blog/medicine-and-public-health/mortality-emergency-threshold-case-revision

12. OKeeffe J, Gang Karume A, Roberts L. Mortality in eastern Democratic Republic of the Congo: a population-based survey following the 2025 M23 offensive and humanitarian funding withdrawal. BMJ Glob Health. 2026 Nov;11(11):e025031. doi:10.1136/bmjgh-2026-025031

13. World Bank Group. World Bank Open Data [Internet]. [cited 2026 Aug 10]. World Bank Open Data. Available from: https://data.worldbank.org

14. Crisis Analysis Team - DRC. Monthly displacement report, Crisis Analysis DR Congo [Internet]. 2026. Available from: https://rdc-analyse.org/files/2026/02/EN_Monthly-displacement-report_January-2026.pdf?utm

15. International Organization for Migration (IOM). DTM RDC — Nord Kivu: Suivi des mouvements, cycle 15 (janvier - février 2026) [Internet]. 2026. Available from: https://dtm.iom.int/fr/reports/rdc-nord-kivu-suivi-des-mouvements-cycle-15-janvier-fevrier-2026

16. DIVISION PROVINCIALE DE LA SANTE. Rapport annuel 2020 - DPS-Nord Kivu Santé [Internet]. 2021 [cited 2026 Aug 10]. Available from: https://fr.scribd.com/document/781741241/Rapport-annuel-2020-DPS-Nord-Kivu-mars-2021-049c967342

17. U.S. President’s Malaria Initiative. Democratic Republic of the Congo Malaria Profile [Internet]. 2023. Available from: https://www.mesamalaria.org/wp-content/uploads/2025/04/DR_CONGO_Malaria_Profile_PMI_FY_2024.pdf

18. WHO. WHO guidelines for malaria [Internet]. [cited 2026 Sep 16]. Available from: https://www.who.int/publications/i/item/guidelines-for-malaria

19. Kasonia K, Brindle H, Manno D, Edwards T, Gardais S, Mambula G, Mossoko Z, Choi EM, Connor NE, Mukadi P, Grais RF, Keshinro B, Roberts CH, Kavunga-Membo H, Bausch DG, Muyembe JJ, Watson-Jones D. Pregnancy and neonatal outcomes in Eastern Democratic Republic of the Congo: a systematic review. Front Glob Womens Health. 2024 Dec 5;5. doi:10.3389/fgwh.2024.1412403

20. McKay G., Black B., Mbambu Kahamba S., Wheeler E., Mearns S., Janvrin A. Not All That Bleeds Is Ebola: How has the DRC Ebola outbreak impacted Sexual and Reproductive Health in North-Kivu? [Internet]. New York, USA: The International Rescue Committee.; 2019 [cited 2016 Oct 15]. Available from: https://www.rescue.org/sites/default/files/document/4416/srhebolareport1172020.pdf

21. Getzzg. COVID-19 epidemiology, health services utilisation and health care seeking behaviour during the first year of the COVID-19 pandemic in Mweso health zone, Democratic Republic of Congo. JOGH [Internet]. 2024 Apr 26 [cited 2026 Aug 27]. Available from: https://jogh.org/2024/jogh-14-05016/

22. Ashar P, Cruz C, Mashet L, Sanza MK. How a legacy of mistrust in DRC has led to 17 Ebola outbreaks in 50 years. BMJ. 2026 Jul 21;394:e100331. doi:10.1136/bmj-2026-100331 PubMed PMID: 42481073.

23. Schaub M. Violent conflict and the demand for healthcare: How armed conflict reduces trust, instills fear, and increases child mortality. Soc Sci Med. 2024 Oct 1;359:117252. doi:10.1016/j.socscimed.2024.117252

24. Carter P, Megnin-Viggars O, Rubin GJ. What Factors Influence Symptom Reporting and Access to Healthcare During an Emerging Infectious Disease Outbreak? A Rapid Review of the Evidence. Health Secur. 2021 Aug 1;19(4):353–63. doi:10.1089/hs.2020.0126 PubMed PMID: 33416425; PubMed Central PMCID: PMC8403196.

25. Shimelis T, Schierhout G, Tadesse BT, Dittrich S, Crump JA, Kaldor JM, Nery SV. Timely health care seeking and first source of care for acute febrile illness in children in Hawassa, southern Ethiopia. PLOS ONE. 2022 Jun 9;17(6):e0269725. doi:10.1371/journal.pone.0269725

26. Bapolisi WA, Karemere H, Ndogozi F, Cikomola A, Kasongo G, Ntambwe A, Bisimwa G. First recourse for care-seeking and associated factors among rural populations in the eastern Democratic Republic of the Congo. BMC Public Health. 2021 Jul 10;21:1367. doi:10.1186/s12889-021-11313-7 PubMed PMID: 34246245; PubMed Central PMCID: PMC8272345.

27. WHO. Measles vaccines: WHO position paper – April 2017 [Internet]. 2017 Apr. Available from: https://iris.who.int/server/api/core/bitstreams/3eb838f7-724d-41d4-9a66-47ed008deb48/content

28. Gavi. Congo, DR | Gavi, the Vaccine Alliance [Internet]. 2026 [cited 2026 Jul 23]. Available from: https://www.gavi.org/partner-countries/africa/congo-dr

29. WHO. Immunization As an Essential Health Service: Guiding Principles for Immunization Activities During the COVID-19 Pandemic and Other Times of Severe Disruption. 1st ed. Geneva: World Health Organization; 2020. 1 p.

30. WHO. Strategic Advisory Group of Experts on Immunization (SAGE) [Internet]. [cited 2026 Oct 5]. Available from: https://www.who.int/groups/strategic-advisory-group-of-experts-on-immunization/working-groups/ebola

31. WHO. Ebola response roadmap [Internet]. [cited 2026 Oct 5]. Available from: https://www.who.int/publications/i/item/10665-131596

